# Determining the antiviral effect of combination therapy for chronic hepatitis B virus infection from clinical data

**DOI:** 10.64898/2026.12.01.26369399

**Authors:** Tyler Cassidy, Giulia Belluccini, Sarafa A. Iyaniwura, Ruy M. Ribeiro, Alan S. Perelson

## Abstract

Chronic hepatitis B virus (HBV) infection is a leading cause of liver cirrhosis and hepatocellular carcinoma. While existing treatments inhibit virus production and drive viral decline, usually they do not clear the viral genomic template from infected cells and viral rebound typically occurs following treatment interruption. As a result, treatment for chronic HBV is currently lifelong and there is a need for new treatment options. Many of these treatment modalities disrupt the production of encapsidated pregenomic RNA (pgRNA) and are natural combination partners for clinically approved nucleos(t)ide analogues (NAs). Here, we use a multiscale viral dynamics model to determine how circulating HBV RNA and HBV DNA dynamics reflect the antiviral effects of combination treatment with an NA and a pgRNA-targeting treatment. We show with analytical approximations that the decline in HBV RNA before the final phase of decay reflects the pgRNA-targeting effectiveness while the corresponding decline in HBV DNA reflects the combined antiviral effects. We next obtain equivalent results for combination therapies that exhibit drug-drug interactions. We verify these results with extensive clinical trial simulations and leverage this mechanistic understanding using a simple phenomenological model to efficiently estimate the effectiveness of both treatment modalities. These results illustrate how different circulating biomarkers can give complementary insight into combination antiviral therapy.

## Introduction

Hepatitis B virus (HBV) infection is one of the most widespread chronic infections in the world, with more than 240 million people affected [25, 31] and chronic HBV infection is a leading cause of both liver cirrhosis and hepatocellular carcinoma. These associated conditions account for roughly 1 million deaths annually [31, 50]. While current therapies, such as nucleos(t)ide analogues (NAs), effectively inhibit viral replication and suppress viral load [20, 31, 36], these treatments are not curative and viral rebound typically occurs rapidly following treatment interruption [1, 30, 31, 35]. There has consequently been increased interest in the development of new treatment modalities for the treatment of chronic HBV [1, 30, 36]. Many of these novel antivirals target the formation of encapsidated pregenomic RNA (pgRNA) within infected hepatocytes, which is a precursor needed for the formation of relaxed circular DNA (rcDNA) and HBV DNA containing virions [24, 31, 36]. Capsid assembly modulators (CAMs) are a class of direct-acting antivirals that target the formation of encapsidated pgRNA and that have demonstrated potent antiviral effects in recent clinical trials [17, 29, 30, 51]. In addition to these CAMs, there are other pgRNA targeting therapies in clinical development. For example, small interfering RNAs (siRNAs) and antisense oligonucleotides (ASOs) directly target viral RNA transcripts, including pgRNA, and thereby decrease the production of encapsidated pgRNA within infected cells [26, 27, 37, 52]. These pgRNA targeting antivirals interrupt a different portion of the viral life cycle than NAs and are thus natural combination partners [3, 35] with CAM and NA combination therapy being tested in recent clinical trials [29, 46].

Viral dynamics modeling provides a quantitative framework to interpret viral kinetic data and has been instrumental to our understanding of different viral infections [21, 38, 39, 40, 41]. Many of these infections, such as HIV, hepatitis C virus (HCV), and HBV, exhibit biphasic declines in circulating viral load during treatment. Viral dynamics models have linked the depth of the first phase of viral load decline during treatment with the effectiveness of the antiviral, which has been very useful in interpreting clinical trial data [13, 23, 32, 34, 38, 39, 41, 47]. We have shown that this relationship holds when considering HBV viral load during CAM monotherapy [9]. Recent clinical trials measure two circulating viral biomarkers, HBV DNA and HBV RNA, and we showed that the relative decline of each of these circulating biomarkers during CAM monotherapy is directly linked to antiviral effectiveness [9]. Indeed, we showed that duration of the first phase of decay differs between HBV RNA and HBV DNA, but the respective declines of these biomarkers at the beginning of the second phase of decline are the same and reflect the efficacy of the CAM [9]. Here, we extend this analysis to combination NA and pgRNA-targeting therapies and show that the circulating dynamics of HBV RNA and HBV DNA separately inform the efficacy of each of the combination partners. To our knowledge, this is the first link between the antiviral effects of individual antiviral agents with circulating viral load data during combination therapy.

We begin by analyzing the dynamics of HBV RNA and HBV DNA during *in silico* combination treatment with an NA and a pgRNA-targeting therapy under the assumption that these two antiviral agents act independently and that the pgRNA-targeting therapy only acts on pgRNA. We derive explicit expressions for the multi-exponential decay of circulating HBV RNA and HBV DNA and show that the relative log-decline in HBV RNA and HBV DNA can distinguish the antiviral effects of the NA and the pgRNA-targeting therapy. We verify this relationship through simulated clinical trials of ABI-H2158 and entecavir [8, 43] and show that our main results hold even while allowing for asymmetric drug-drug interactions. Finally, we propose a simple and computationally efficient approach to infer the antiviral effectiveness of combination pgRNA-targeting and NA treatment from HBV RNA and HBV DNA dynamics.

## Methods

### Multiscale model of chronic hepatitis B infection

We previously developed and fit 57 model variants of a multiscale model of HBV infection and treatment to the HBV RNA, HBV DNA, and ALT data from the phase I trial of a first-generation CAM, vebicorvir [28]. In general, these models were first formulated as a system of structured partial differential equations (PDE) in time and time-since-infection of an infected hepatocyte, and then simplified by integrating over the age-structure and thus reduced to a set of ordinary differential equations (ODEs). The model that we use in the following analysis corresponds to the best-fitting model of the prior analysis and is illustrated in Fig. 1. We are primarily interested in viral dynamics during the first few weeks following treatment initiation in the following analysis and thus do not include cccDNA dynamics in our modelling.

**Figure 1:**
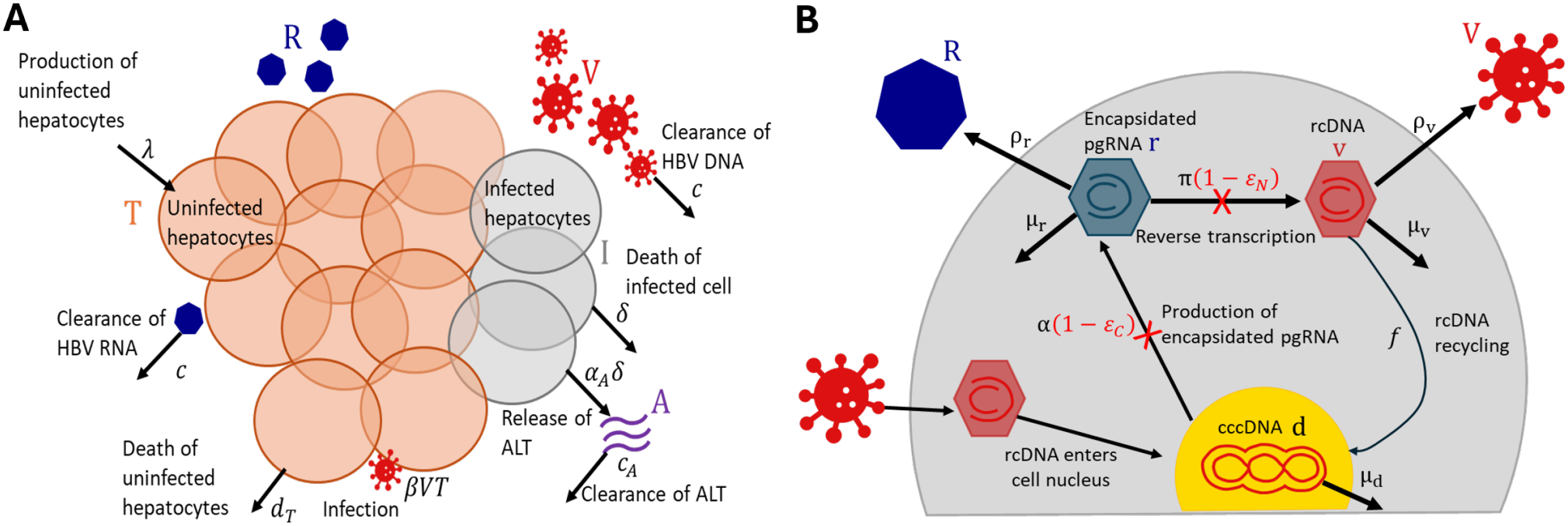
Diagram of the multiscale model of chronic HBV infection. Panel A shows the HBV extracellular dynamics while Panel B shows the intracellular dynamics within infected hepatocytes. In the ODE formulation of the model, *P* and *C* represent the total amount of encapsidated pgRNA and rcDNA within all infected cells at time *t*. Treatment with pgRNA targeting treatments inhibits the production of encapsidated pgRNA with an effectiveness of *ε*_*C*_, where *ε*_*C*_ ∈ [0, 1] while treatment with a NA inhibits reverse transcription of encapsidated pgRNA to rcDNA with effectiveness *ε*_*N*_, where *ε*_*N*_ ∈ [0, 1]. Figure adapted from [9, 28] under a Creative Commons Attribution License.

Broadly, we consider the dynamics of uninfected hepatocytes (*T* (*t*)), infected hepatocytes (*I*(*t*)), circulating HBV RNA (*R*(*t*)), and HBV DNA (*V* (*t*)) at the extracellular scale, and the total intracellular concentration of encapsidated pgRNA (*P* (*t*)) and rcDNA (*C*(*t*)). At the extracellular scale, uninfected hepatocytes, *T* (*t*), are produced at a constant rate *λ* and cleared at per capita rate *d*_*T*_. These uninfected hepatocytes are infected by HBV (*V* (*t*)) at constant rate *β* and the resulting infected hepatocytes are cleared with a per capita rate *δ*. We model the intracellular dynamics of encapsidated pgRNA and rcDNA using a time-since-infection structured PDE derived in Iyaniwura et al. [28].

In the model, encapsidated pgRNA is produced at a constant rate *α* and the antiviral effects of pgRNA targeting therapies is modeled by reducing *α* by a constant factor (1 − *ε*_*C*_(*t*)) during the treatment period, where *ε*_*C*_(*t*) ∈ [0, 1] represents the, possibly dose-dependent, antiviral effectiveness of the therapy. Encapsidated pgRNA decays intracellularly at rate *µ*, is reverse transcribed into encapsidated rcDNA with rate constant *π*, or is secreted by infected cells as enveloped HBV RNA containing particles into the circulation at rate *ρ* per cell. Following the reverse transcription of intracellular encapsidated pgRNA, intracellular rcDNA either decays at rate *µ* or is assembled into viral particles containing HBV DNA and secreted with rate *ρ* per cell.

We use the Cardozo et al. [6] model for the dynamics of ALT, *A*(*t*), where ALT is produced at a constant background rate *s* that is independent of infected hepatocytes and cleared at per capita rate *c*_*A*_. We also assume that a dying infected hepatocyte releases an amount *α*_*A*_ of ALT, so the production rate of ALT by infected hepatocytes is *α*_*A*_*δ*.

Using standard techniques [7, 19, 28], it is possible to show that, if the model parameters are independent of infection age, the PDE model is equivalent to the following system of ODEs

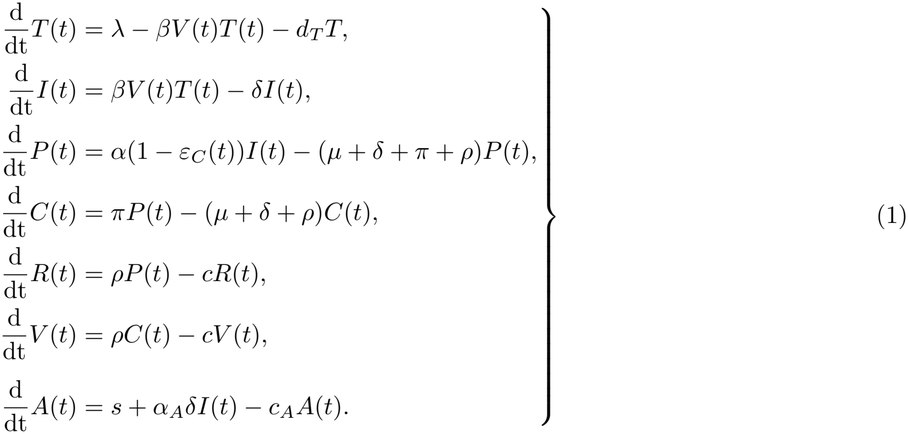

The initial conditions of the model corresponding to the untreated viral set point are given in the Supplemental Information of Iyaniwura et al. [28] and can be derived from the structured PDE [7].

As previously detailed [9, 28], we did not consider the effect of time-varying CAM concentrations during daily or twice daily adminisitration. Rather, we assumed the antiviral effect is constant during treatment. As the dose size and frequencies in clinical trials are typically chosen so that the drug concentration remains well-above the EC50, this is a common assumption in viral dynamics models [15, 16, 19, 22, 28, 53]. We modeled the waning drug-effect following treatment cessation on day 13 using the maximal effect model given by

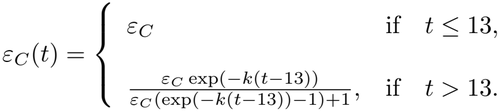

### Modeling combination pgRNA-targeting and NA treatment

As pgRNA-targeting therapies act on a different portion of the viral life cycle than NAs, they are natural candidates for combination therapy [29, 46]. We now use our multiscale model to predict the viral dynamics during combination CAM and NA treatment. We follow Gonçalves et al. [19] and model the antiviral effect of the NA by decreasing the rate of reverse transcription of pgRNA to generate rcDNA, *π*, by a factor of (1 − *ε*_*N*_). Here, *ε*_*N*_ ∈ [0, 1] is the antiviral effectiveness of the nucleoside analogue and we again assume that the drug effect is constant during daily therapy. We include the antiviral effect of the NA in Eq. (1) by updating the differential equation for *C*(*t*) to be

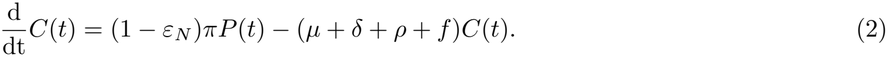

However, as NAs terminate, rather than inhibit, reverse transcription and the HBV polymerase’s RNase H activity degrades encapsidated pgRNA during reverse transcription [10], we assume that encapsidated pgRNA is still lost despite the NA-mediated termination of reverse transcription. We therefore leave the differential equation for *P* (*t*) unchanged. It is important to note that, in this prospective model of combination CAM and NA treatment, we make the common assumption that the antiviral effect of the NA is independent of its combination partner [16, 19]. However, we later relax this assumption and allow for drug-drug interactions between pgRNA-targeting therapies and NAs.

### Viral load data

To parameterize the model, we consider the longitudinal HBV RNA, HBV DNA, and ALT measurements in 26 participants from the phase I, randomized, placebo-controlled, multiple ascending dose clinical trial of ABI-H2158, also known as firzacorvir [1]. We consider the viral load data from 26 HBeAg-positive participants with chronic HBV infection who were randomized to receive 100 mg daily (QD) (*n* = 7), 300 mg QD (*n* = 6), 500 mg QD (*n* = 7), or 300 mg twice daily (BID) (*n* = 6) oral doses of ABI-H2158 for 14 days. HBV RNA, DNA, and ALT concentrations were measured on days 0 (start of treatment), 1, 7, 13 during treatment and following treatment cessation, on days 14, 21, 28, and 56. We converted IU to copies of HBV DNA using the conversion factor of 5.82 copies/IU when fitting our model to the HBV DNA data [18]. We converted U/mL to copies/mL of HBV RNA using the conversion factor of 0.18 U/copy when fitting our model to the HBV RNA data [1].

We use the parameters obtained from fitting the ABI-H2158 trial, as this CAM was tested in a phase II trial of combination therapy with entecavir [1, 4]. However, this data has not been published.

### Model parameterization

Previously, we fit the model solutions simultaneously to the longitudinal HBV RNA (*R*(*t*)), HBV DNA (*V* (*t*)), and ALT (*A*) measurements of participants in the phase I trial of ABI-H2158 using a nonlinear mixed-effects approach implemented in Monolix [33, 45]. The details of our parameter estimation, including identifiability analysis, and the statistical, covariate, and error models used in our fitting are given in Cassidy et al. [9], Iyaniwura et al. [28].

We fixed some model parameters to estimates from the literature. In the absence of infection, the liver is estimated to have approximately 2 *×* 10^11^ hepatocytes [14]. Dividing this number by 15 L of extracellular fluid, as in prior modeling, we thus assumed that hepatocyte concentration in an uninfected liver is *T*_∗_ ≈ 1.3 *×* 10^7^ cells/mL [28, 38]. The half-life of uninfected hepatocytes is approximately 6 months (~ 180 days) [44], which corresponds to a per capita death rate of *d*_*T*_ = log_*e*_(2)*/*180 ≈ 0.004 /day. In the absence of infection, the steady-state concentration of hepatocytes is given by *T*_∗_ = *λ/d*_*T*_, from which we calculate *λ* = *d*_*T*_ *T*_∗_ = 5.2 *×* 10^4^ cells/mL/day. We fixed the per capita clearance rate of HBV RNA and HBV DNA to *c* = 1/day and the degradation rate of intracellular encapsidated pgRNA and rcDNA as *µ* = 0, based on our prior analysis [28].

### Estimated parameters

We estimated the infection rate, *β*, and the death rate of infected cells *δ*, and at the intracellular level, the production rate of encapsidated pgRNA, *α*, the reverse transcription rate of encapsidated pgRNA to rcDNA, *π*, and the secretion rates of HBV RNA and HBV DNA (*ρ*). We also estimated the ALT background production rate, *s*, the ALT clearance rate, *c*_*A*_, and the initial concentration of ALT, *A*_0_. We estimated both the effectiveness, *ε*_*C*_, and washout rate, *k*, of ABI-H2158.

All model parameters except *ε*_*C*_ follow a log-normal distribution, whereas the parameter capturing CAM effectiveness, *ε*_*C*_, follows a logit-normal distribution in the open interval (0, 1) and we include a dose dependent covariate on *ε*_*C*_. We included inter-individual variability for all estimated parameters except the secretion rate of intracellular pgRNA and rcDNA, *ρ*, and clearance rate of ALT, *c*_*A*_. Full details are given in [9, 28].

## Results

### Model fits

We used our previous model fits, obtained using Monolix [45], to the phase I study of ABI-H2158 [9] to demonstrate that the multiscale model (1) can capture viral dynamics during pgRNA-targeting therapy. The individual fits to HBV RNA, HBV DNA, and ALT are presented in [9] and the estimated population parameters are given in Table 1. We sampled 500 parameter sets, generating 500 virtual participants, from the posterior distributions for each dose group and simulated 14 days of ABI-H2158 monotherapy. We compare the resulting simulated HBV RNA and HBV DNA dynamics against the observed data for the trial participants in Fig. 2, which illustrates that the multiscale model is able to capture clinically observed viral load dynamics, including the biphasic viral decline during treatment and subsequent viral rebound following treatment cessation. This model fitting, and the associated population parameters, anchors the following model analysis and simulation studies against clinical data.

**Table 1:** Population parameters estimated by fitting Eq. (1) to the ABI-H2158 viral load data. %RSE is the percent relative standard error in the estimate of each parameter, while parameters that were estimated at the population level, and thus without inter-individual variability, are denoted as fixed, while *c* and *µ* were not estimated following our prior analyses [28]. These estimates were first reported in [9].

| **Parameter** (units) | Fixed effect (%RSE) | Random effect (%RSE) |
|---|---|---|
| *ε<sub>C</sub>* (100mg QD) | 0.987 (0.4) | 0.61 (23.0) |
| *ε<sub>C</sub>* (300mg QD) | 0.995 (40.4) | 0.61 (23.0) |
| *ε<sub>C</sub>* (500mg QD) | 0.994 (72.6) | 0.61 (23.0) |
| *ε<sub>C</sub>* (300mg BID) | 0.993 (55.4) | 0.61 (23.0) |
| *β* (mL/copies/day) | 7.76 × 10<sup>−9</sup> (3.2) | 0.16 (68.4) |
| *α* (copies/cell/day) | 633.87 (4.2) | 0.53 (15.5) |
| *π* (1/day) | 187.07 (7.5) | 0.38 (15.9) |
| *δ* (1/day) | 0.059 (13.7) | 0.136 (NaN) |
| *ρ* (1/day) | 2.61 (36.7) | Fixed |
| *c* (1/day) | 1 (Not estimated) | Not estimated |
| *μ* (1/day) | 0 (Not estimated) | Not estimated |
| *c<sub>A</sub>* (1/day) | 0.28 (91.8) | Fixed |
| *A*<sub>0</sub> (U/L) | 30.48 (3.2) | 0.24 (14.8) |
| *A<sub>ue</sub>* (U/L) | 19.63 (18.1) | 0.45 (37.5) |
| *k* (1/day) | 1.5 (9.3) | 0.058 (112) |

**Figure 2:**
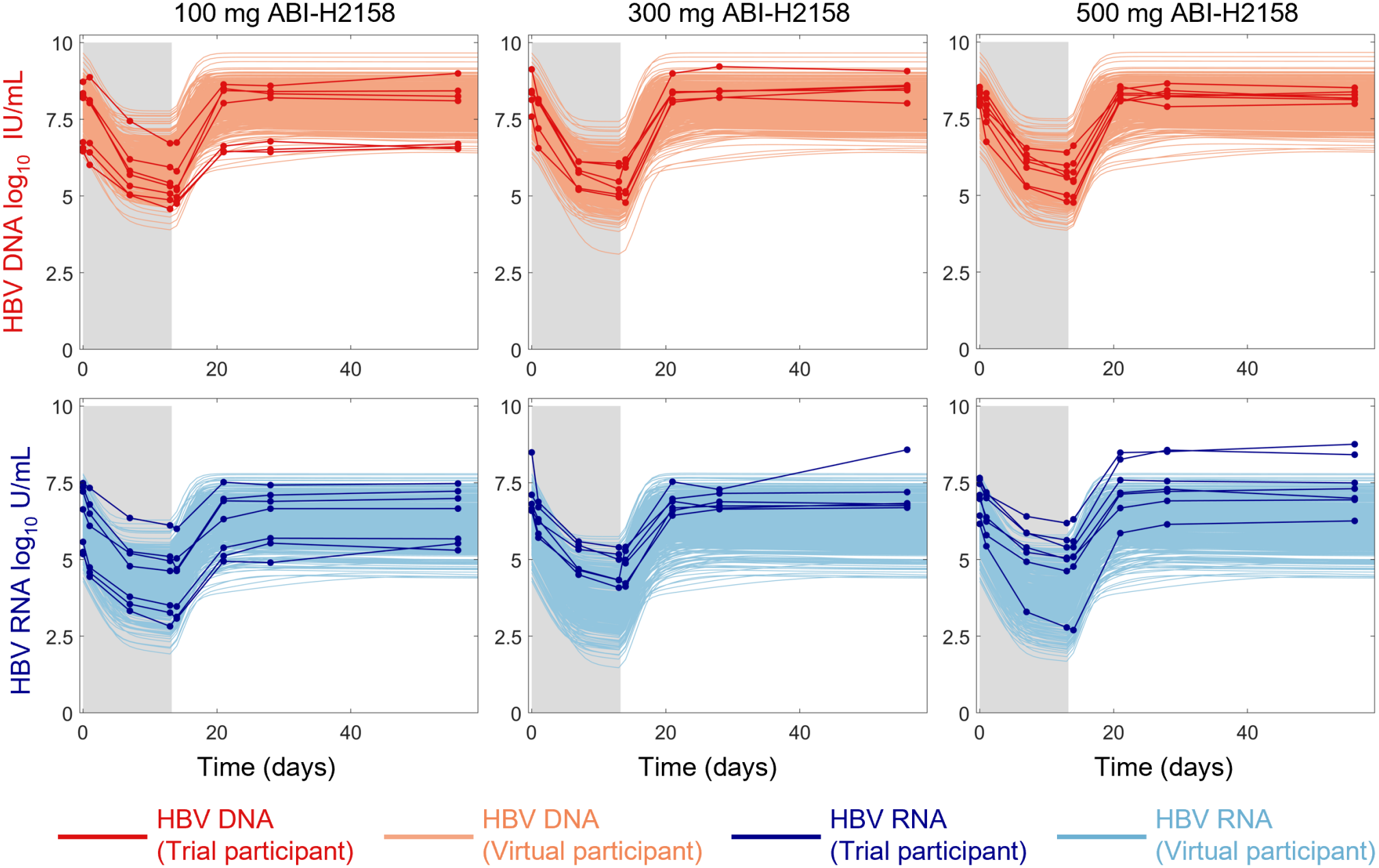
Comparison of the observed HBV RNA and HBV DNA dynamics during ABI-H2158 monotherapy against model simulations. The upper row compares the observed HBV DNA dynamics against model simulations for 500 virtual participants sampled from the posterior parameter distributions for 100 mg, 300 mg, or 500 mg QD of ABI-H2158, from left to right. The lower row shows the observed and simulated HBV RNA dynamics for the trial and virtual participants. In all cases, the model simulations are shown as continuous curves, while the viral load data are shown as solid circles connected by a linear interpolant.

### Analysis of HBV dynamics during combination NA and pgRNA-targeting therapy

HBV RNA and HBV DNA dynamics during CAM monotherapy directly reflect the CAM antiviral effectiveness [9]. Here, we establish the analogous result for combination NA and pgRNA-targeting treatments under the assumption that these therapies act independently. Our analysis relies on the common assumption that new infections following treatment with highly effective direct-acting antivirals are negligible [19, 22, 53]. We expect ABI-H2158 and other contemporary pgRNA-targeting treatments to be sufficiently potent *in vivo* for this assumption to hold [1, 9]. Without new infections after treatment initiation, the infected cell dynamics are given by *I*(*t*) = *I*_0_*e*^−*δt*^. Consequently, the concentration of encapsidated pgRNA and rcDNA within infected hepatocytes satisfies

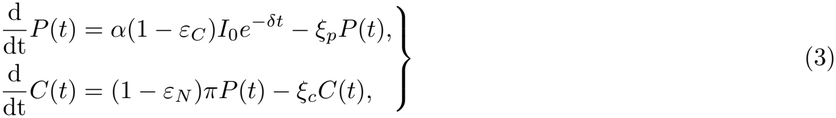

where the intracellular decay of pgRNA and rcDNA during combination treatment occurs at rates *ξ*_*p*_ = *π* + *δ* + *ρ* + *µ* and *ξ*_*c*_ = *ρ* + *µ* + *δ*, respectively. We thus obtain

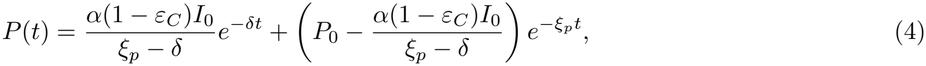

where the final term corresponds to the decay of encapsidated pgRNA that was formed prior to treatment initiation. This preformed encapsidated pgRNA decays at rate *ξ*_*p*_ *>* 180/day (see Table 1) and the concentration of intracellular encapsidated pgRNA rapidly approaches

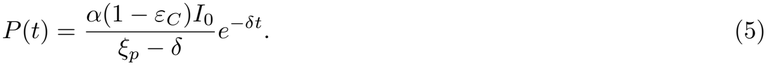

### Analysis of HBV RNA dynamics

Using the expression in Eq. (4), we solve the resulting ODE for *R*(*t*)

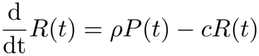

to find

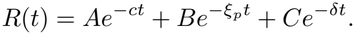

As we assume that, for these chronically infected participants, the system was at the viral set point prior to treatment initiation at time *t* = 0, the initial conditions imply *cR*(0) = *ρP* (0) and *αI*(0) = *ξ*_*p*_*P* (0). We can therefore write the coefficients *A, B*, and *C* in terms of *R*(0) via

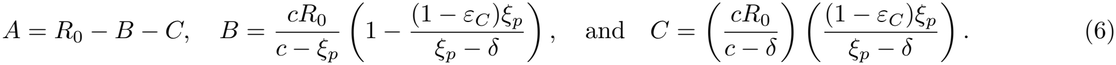

As *ξ*_*p*_ *>* 180*/*day, the term 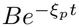 approaches zero extremely rapidly so that the HBV RNA dynamics are, to a good approximation, given by

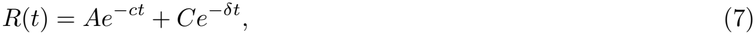

which decays in a biphasic manner.

We have previously shown that, for 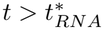, where

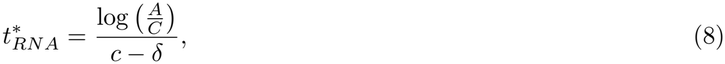

the HBV RNA dynamics are dominated by the slowly decaying term *Ce*^−*δt*^ [9]. Consequently, 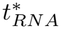 marks the beginning of the final phase of decline in HBV RNA and, during pgRNA-targeting monotherapy, [9]

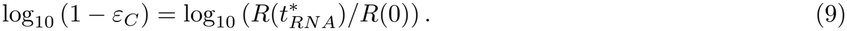

From Eq. (8), it is straightforward to calculate

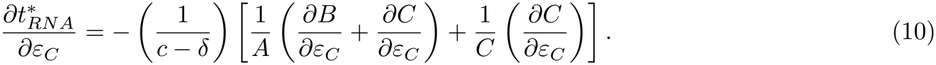

The parameter estimates in Table 1 imply that *δ < c < ξ*_*p*_, so both 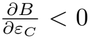 and 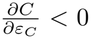. Consequently, as *A >* 0 and 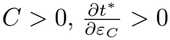, so that 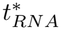, and thus the duration of the first phase of decline, is a strictly increasing function of the pgRNA-targeting antiviral effectiveness *ε*_*C*_, analogous to the case with HCV [38].

We note that the preceding analysis holds if *ε*_*C*_ = 0, which would correspond to NA monotherapy, although the coefficient *A* is negative in this case as the production of encapsidated pgRNA is unaffected by NA treatment. Our modelling predicts that, during NA monotherapy, HBV RNA levels thus briefly remain near pretreatment levels, before undergoing monophasic decline at rate *δ* due to the death of infected hepatocytes. Similar HBV RNA dynamics have been reported during NA monotherapy in recent clinical trials [29, 46].

### Analysis of HBV DNA dynamics

We now turn to the dynamics of HBV DNA during combination NA and pgRNA-targeting treatment. Using the expression for *P* (*t*) in Eq. (5), the intracellular rcDNA concentration satisfies

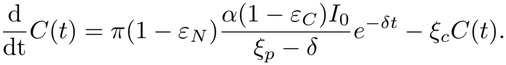

It follows that

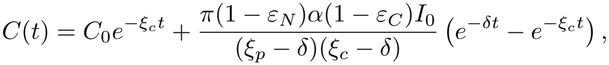

where *C*_0_ and *I*_0_ correspond to the pretreatment viral set point. Solving the ODE for HBV DNA

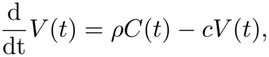

we obtain

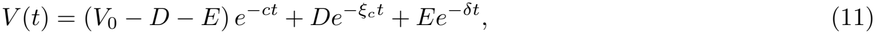

where we again use the fact that the initial conditions correspond to the viral set point to write these coefficients in terms of *V*_0_ as

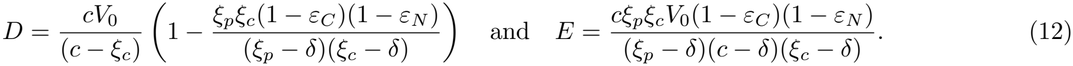

Here, rather than the biphasic decline of HBV RNA, we observe triphasic decay of HBV DNA during combination treatment. The term 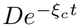 represents the secretion of rcDNA that was formed prior to treatment initiation and leads to a slight lag between treatment initiation and the beginning of decay of circulating HBV DNA concentrations. As was the case of HBV RNA, we wish to predict the beginning of the final phase of HBV DNA decline, which we denote by 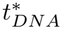. However, the triphasic, rather than biphasic, decline prevents us from directly applying the same analysis as for HBV RNA. We begin by neglecting the time-lag due to the dynamics of intracellular rcDNA so that HBV DNA decays biphasically with rates *c* and *δ* with circulating dynamics given by

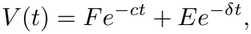

where we set *F* = *V*_0_ − *D* − *E* for notational convenience. A first approximation of 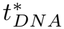 is then given by

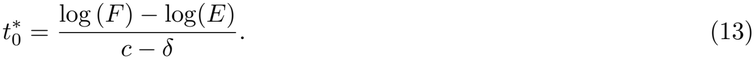

In the Appendix, we treat the term 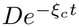 as a perturbation from biphasic decline. We then solve the resulting perturbation problem to write 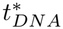 as a function of 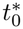 and this perturbation. We then determine the value of 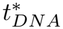 numerically and show that 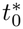 is a very good approximation of 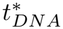. This perturbation argument shows that the secretion of preformed rcDNA does not significantly influence the dynamics of HBV DNA during treatment. Consequently, we neglect the term 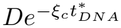, which incurs a relative error on the order of 10^−5^ for the population parameters in Table 1, and calculate

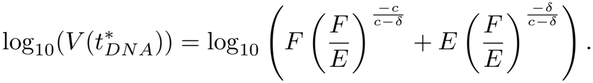

We rewrite this term as

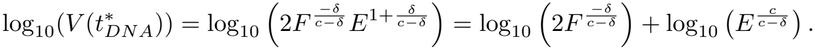

At the viral set point prior to treatment, Eq. (1) implies *παI*_0_ = *ξ*_*p*_*ξ*_*c*_*C*_0_. We therefore obtain

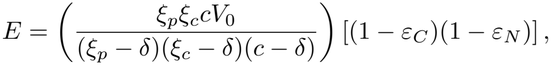

which, recalling that *ξ*_*p*_ *>* 180, *δ* ≈ 1*/*20, *ρ* ≈ 50*/*20, *c* = 1/day, and *ξ*_*c*_ = *ρ* + *δ*, we approximate by

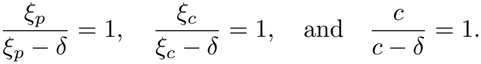

These ratios are all of the form

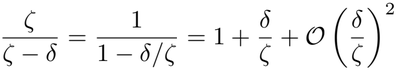

with *ζ* ≥ 1, which implies that the error in these approximations is on the order of *δ* ≈ 10^−2^. Altogether, these approximations give

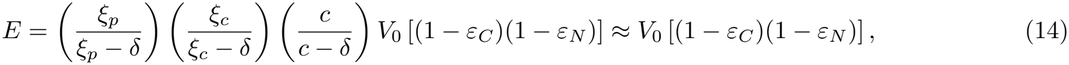

so that, for highly effective pgRNA-targeting treatments with *ε*_*C*_ ≈ 1 and NAs with *ε*_*N*_ ≈ 1, *E* is negligible compared to *V*_0_.

Next, we turn to *F* = *V*_0_ − *D* − *E*, and show that the influence of this term is negligible at 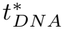. Using the above approximations, we find

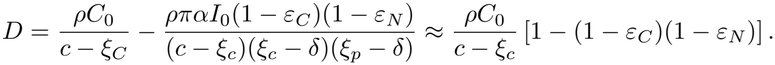

Then, for highly effective pgRNA-targeting treatments and NAs, 1−(1−*ε*_*C*_)(1−*ε*_*N*_) ≈ 1, so recalling that *ρC*_0_ = *cV*_0_, *c* = 1, and *ξ*_*c*_ = *ρ* + *δ* ≈ 2.5 gives

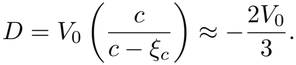

Consequently, 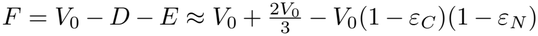, which we can bound above by *F <* 2*V*_0_. The mean baseline HBV DNA concentration in the ABI-H2158 monotherapy trial was *V*_0_ = 10^7.9^ copies/mL and it follows that

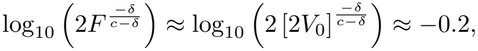

which is negligible compared to log_10_(*V*_0_). Thus, we obtain

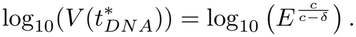

Then, our approximation for *E* in Eq. (14) and estimate of *c* ≈ *c* − *δ* gives

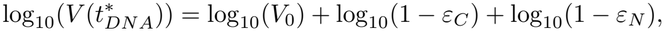

which implies that

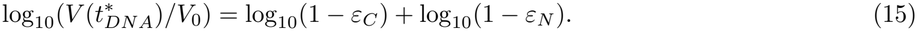

This approximation links the relative HBV DNA decay from baseline during combination pgRNA-targeting treatments and NA treatment to the transition between the final two phases of decay to the effectiveness of both the pgRNA-targeting treatment and NA. More importantly, using Eq. (9), we rewrite Eq. (15) as

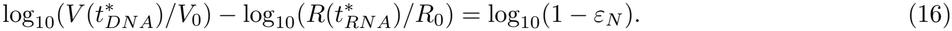

Consequently, the larger relative decay of HBV DNA before the final phase of decline compared to HBV RNA reflects the antiviral effectiveness of the NA. This result implies that measuring both HBV RNA and HBV DNA during combination pgRNA-targeting and NA treatment directly informs the antiviral effect of each combination partner.

In the case of NA monotherapy and in contrast to HBV RNA, our analysis predicts that HBV DNA will still undergo biphasic decline. Our analysis shows that the depth of HBV DNA decline during the rapid phase of decline corresponding to the antiviral effect of the NA, as was observed using a viral dynamics model that did not incorporate the intracellular viral life cycle [34].

### Identifying combination antiviral effect during clinical trial simulations of ABI-H2158 and entecavir combination therapy

We next to test the predictions in Eqs. (15) and (16) that HBV RNA and HBV DNA dynamics reflect the antiviral effect of the combination partners using the combination of ABI-H2158 and entecavir [1]. This combination was clinically tested, but the trial was halted due to elevated ALT in participants and the data has not been published [4]. We generated virtual populations by sampling from the posterior population parameter distributions obtained by fitting the clinical data from the ABI-H2158 trial, as in other modeling studies [12, 15, 42]. We assumed that the NA effectiveness, *ε*_*N*_, follows a logit-normal distribution in (0, 1) with the same variance as *ε*_*C*_ and mean effect 0.96, as determined previously for entecavir [49]. We then sampled from this distribution to obtain the NA effect for each virtual participant. We sampled 5000 parameter sets from these distributions to represent 5000 plausible trial participants [5, 8]. We simulated the viral DNA and RNA in the periphery by solving the viral dynamics model Eq. (1) for each of the 5000 virtual trial participants. Here, it is important to note that this synthetic data was generated using the full multiscale model that includes new infections during treatment. This analysis thus tests if the approximations used in the derivation of Eq. (16) hold when allowing for new infections. We performed 10,000 bootstrapped multicohort clinical trials where entecavir was combined with either 100 mg, 300 mg, or 500 mg QD of ABI-H2158, for 12 weeks, in cohorts of 13 participants at each dose level. This design mirrors the phase II trial of vebicorvir and entecavir combination therapy [46] and tests if our method can capture the population antiviral effectiveness from the median HBV RNA and HBV DNA response to combination treatment in cohorts of 13 virtual individuals.

We show the bootstrapped median and 95% confidence intervals of the relative decline in HBV RNA and HBV DNA in 13 virtual participants during 12 weeks of simulated combination ABI-H2158 and entecavir therapy in Fig. 3. To test our method of predicting the antiviral effect of the pgRNA-targeting treatment during combination treatment, we compare the bootstrapped median relative log-decline in HBV RNA in the 13 participants in each dose cohort of the simulated trial at days 7, 10, 14, 28, 56, and 84 against log_10_(1 −*ε*_*C*_), where *ε*_*C*_ is the known CAM population effectiveness given in Table 1. We note good agreement between the population value of log_10_(1 − *ε*_*C*_), which is shown as a horizontal line, and the median relative log-decline of HBV RNA across the virtual clinical trials during the rapid phase of decline, in all cases, as illustrated by the intersection of the dark horizontal line at log_10_(1 − *ε*_*C*_) and the simulated relative log-decline of HBV RNA at the beginning of the final phase of decline. Further, we also observe good agreement between the light horizontal line at the combined antiviral effectiveness log_10_(1 − *ε*_*C*_) + log_10_(1 − *ε*_*N*_) and the simulated relative log-decline in HBV DNA at the end of the first phase of decline. Consistent with our analytical approximations, these simulated clinical trials confirm that the early HBV RNA dynamics during combination therapy reflect the antiviral effectiveness of the CAM and that the HBV DNA dynamics reflect the combination antiviral effect of the CAM and NA.

**Figure 3:**
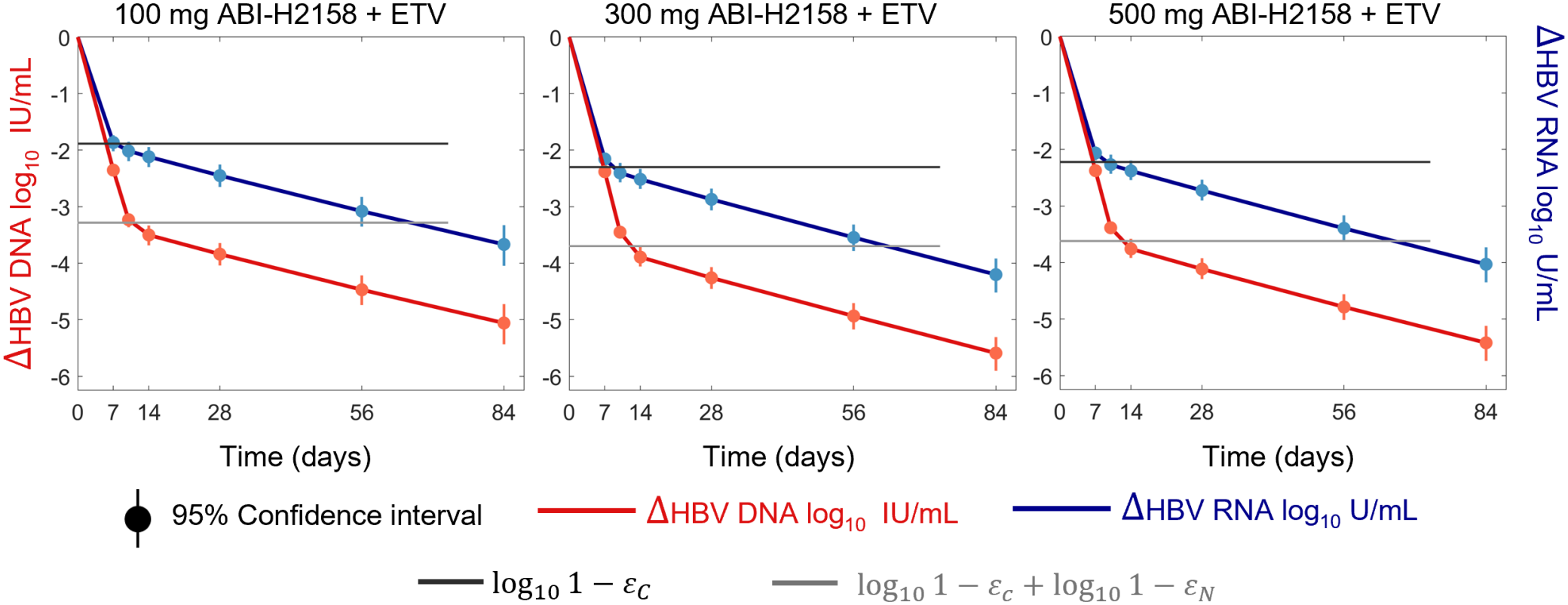
Simulated clinical trial results for ABI-H2158 and entecavir combination therapy. The median and 95% confidence interval for the relative HBV DNA (lower, red line) and HBV RNA (upper, blue line) dynamics based on 10,000 bootstrapped virtual clinical trials of ABI-H2158 and entecavir combination therapy in 13 participants in each dose cohort. The upper horizontal line shows log_10_(1 −*ε*_*C*_), where *ε*_*C*_ is the previously estimated population effectiveness of ABI-H2158 at the given dose level and the lower horizontal line shows the log_10_ (1 − *ε*_*C*_) + log_10_(1 − *ε*_*N*_) where *ε*_*N*_ is the population effectiveness of entecavir.

### Identifying drug-drug interactions from viral dynamics

We have thus far developed a simple procedure to identify the constituent antiviral effectivenesses of pgRNA-targeting and NAs during combination therapy under the assumption that these antivirals act independently. We now extend this approach to the case where these antivirals can have synergistic or antagonistic interactions and only consider combination therapy. We model the effect of NA treatment on the pgRNA-targeting therapy by multiplying the term (1 − *ε*_*C*_), which captures the antiviral effect during monotherapy, by 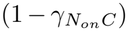, where 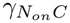 captures the directed drug-drug interaction of the NA on the pgRNA-targeting therapy. We also consider the effect of the pgRNA-targeting therapy on the NA and multiply the NA’s antiviral effect by 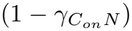 to capture this interaction. Here, 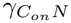 captures the effect of the pgRNA-targeting therapy on the monotherapy effect of the NA. The parameters 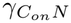 and 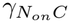 distinguish between synergistic and antagonistic interactions, with positive values corresponding to synergistic interactions and negative values corresponding to antagonistic interactions. These interactions have two extremes that correspond to maximal antagonism that removes the antiviral effect of the combination partner, or maximal synergy that leads to full inhibition of pgRNA production or reverse transcription. These extremes correspond to the bounds

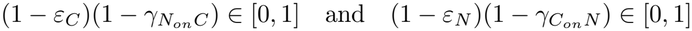

which give

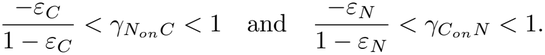

The case 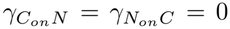 corresponds to Bliss independence of the antivirals, as studied above. This model for drug-drug interactions is similar to the general pharmacodynamic interaction model proposed by Wicha et al. [48], although, as mentioned, we do not consider pharmacokinetic effects and we use a different sign convention for antagonism and synergy. Under this model for drug-drug interactions, the multiscale model Eq. (1) becomes

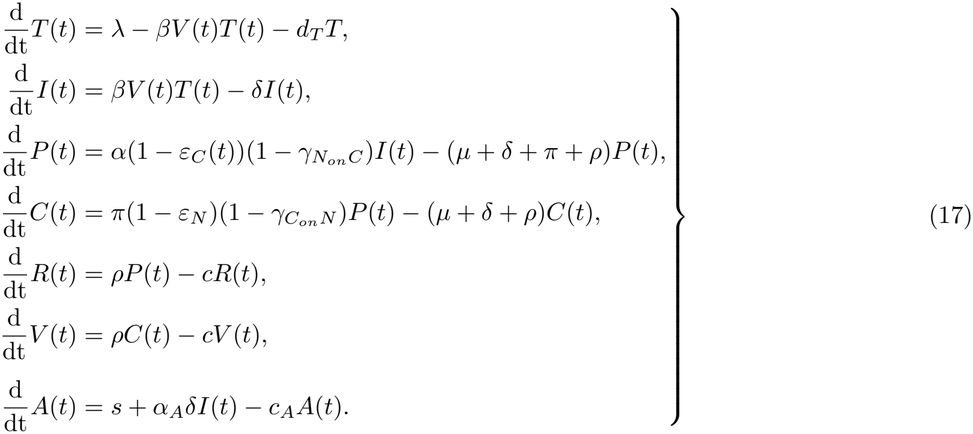

The drug-drug interaction terms only appear as products with the respective drug effect, i.e. the term 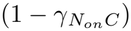 appears only as a product with (1 −*ε*_*C*_) and 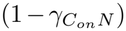 appears only as a product with (1 −*ε*_*N*_). Thus, the analysis leading to Eq. (9) and Eq. (15) follows verbatim for this more general model to give

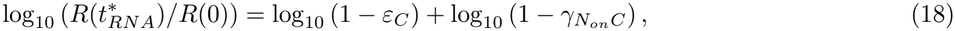

and

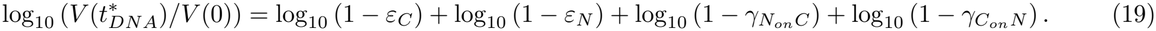

Here, these drug-drug interactions also influence the beginning of the final phase of decline and thus the values of 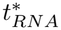 and 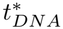. We note that, in the theoretical limit of 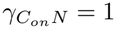 or 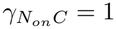, HBV DNA or HBV RNA do not decay biphasically and the corresponding 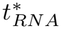 or 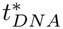 are not well-defined.

Consequently, the HBV RNA and HBV DNA dynamics continue to reflect the antiviral effect during combination therapy with possible drug-drug interactions. However, if the antiviral effect of each combination partner, *ε*_*C*_ and *ε*_*N*_, can be identified from monotherapy trials, then the viral dynamics during combination therapy will reflect the drug-drug interactions between the combination partners. To illustrate this, we simulate combination pgRNA-targeting and NA treatment using the population parameters for the multiscale model given in Table 1 with *ε*_*C*_ = 0.996 and *ε*_*N*_ = 0.96. In Fig. 4, we show the resulting HBV RNA and HBV DNA dynamics for four pairs 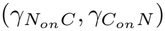 that represent distinct interaction scenarios. We note good agreement between relative decay in HBV RNA and HBV DNA at the beginning of the final phase of decline and the predictions of Eq. (18) and Eq. (19). In all cases, synergistic interactions lead to deeper declines in the corresponding biomarker and antagonistic interactions dampen the antiviral effect. These results illustrate how the mechanistic understanding of HBV RNA and HBV DNA declines during combination therapy can identify drug-drug interactions in the case where the monotherapy antiviral effectivenesses, *ε*_*C*_ and *ε*_*N*_, are known. Furthermore, coupling Eq. (18) and Eq. (19) with known monotherapy effectiveness can identify drug-drug interactions that are asymmetric, as shown in panels A and B.

**Figure 4:**
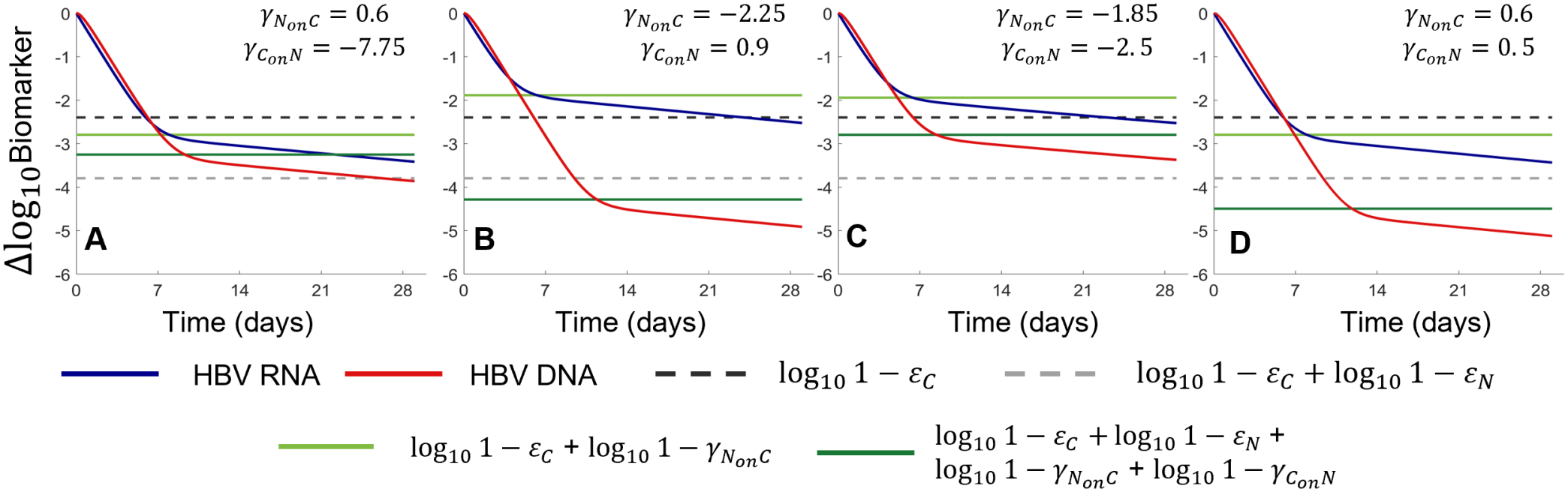
Relative decline in HBV RNA and HBV DNA reflects drug-drug interactions during combination therapy. The relative decline in HBV RNA and HBV DNA during combination pgRNA-targeting and NA therapy where the combination partners have drug-drug interactions with strengths given in each panel. In all cases, predicted HBV RNA and HBV DNA dynamics obtained by simulating Eq. (17) using the population parameters in Table 1 are shown as solid blue and red lines, respectively. The horizontal dashed lines reflect the predicted antiviral effectiveness of combination treatment under the assumption of Bliss independence, while the horizontal solid lines are the predicted antiviral effects of the combination partners when allowing for drug-drug interactions. The pairs 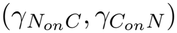 used in each scenario are given in each panel.

### Efficient estimation of combination ABI-H2158 and entecavir effectiveness using a simple biexponential model

We have thus shown by analytical approximation, and verified numerically using the full model without approximations, that the relative declines in HBV RNA and HBV DNA prior to the final phase of decline directly inform the antiviral effect of ABI-H2158 and entecavir during combination therapy, which validates our earlier assertion that new infections during treatment can be neglected. We now use this mechanistic understanding to estimate the antiviral effectivenesses *ε*_*C*_ and *ε*_*N*_ without the computational cost and frequent measurements needed to fit the mechanistic model Eq. (1) to the entirety of the HBV RNA, HBV DNA, and ALT data. We recall that both the HBV RNA and HBV DNA dynamics during combination therapy are approximately biphasic, with the final phase of decay beginning on days 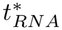 and 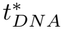, respectively. As the decay rates *c* and *δ* are shared between HBV RNA and HBV DNA, the simplest model for the biphasic decline of HBV RNA and HBV DNA is

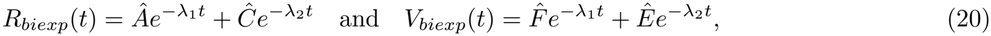

where *R*_*biexp*_(*t*) and *V*_*biexp*_(*t*) denote the biexponential approximation to HBV RNA and HBV DNA dynamics during combination therapy, and the constants 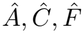, and *Ê* approximate those in Eq. (7) and Eq. (12). The transition between these two phases of decline, for HBV RNA and HBV DNA, respectively, is given by

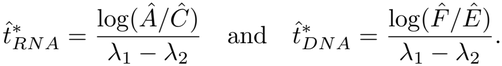

The relative decline of HBV RNA and HBV DNA at the transition between the biphasic declines is

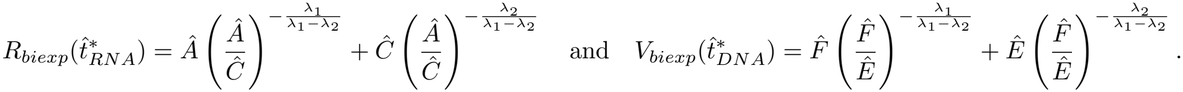

The first phase of decline occurs at the natural clearance rate of HBV RNA and HBV DNA. Based on our analysis of the vebicorvir and ABI-H2158 trials [9, 28], we therefore set *λ*_1_ = 1/day, which leaves five parameters to estimate from HBV RNA and HBV DNA dynamics during combination ABI-H2158 and entecavir treatment with inter-individual variability. We generated synthetic HBV RNA and HBV DNA data during combination ABI-H2158 and entecavir treatment by simulating the multiscale model Eq. (1) for 30 virtual participants randomly sampled from the 5000 previously generated and sampling the solutions *R*(*t*) and *V* (*t*) at *t*_*i*_ = 0, 1, 6, 9, 13, 20, which is a clinically realistic sampling schedule. We then perturbed these values to obtain the synthetic data via

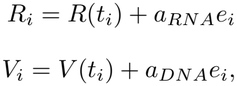

where *a*_*RNA*_ and *a*_*DNA*_ are the error parameters estimated when fitting the model to the ABI-H2158 data and *e*_*i*_ ~ *N* (0, 1) is Gaussian noise. We fit the biexponential model Eq. (20) to this synthetic data using Monolix. We then estimate the CAM and NA effectiveness by re-arranging Eq. (9) to obtain

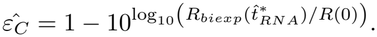

Similarly, we re-arrange Eq. (16) to find

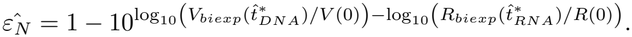

In Fig. 5A and B, we show the percent relative error between the estimated values of 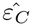 and 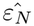, obtained by fitting the biexponential model in (20), and the antiviral effectivenesses *ε*_*C*_ and *ε*_*N*_ from the full multiscale model for each of the 30 virtual participants. Both estimated effectivenesses, 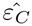 and 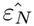, are good approximations of the values, *ε*_*C*_ and *ε*_*N*_, with median relative errors of 0.34% and −1.1% for the ABI-H2158 and entecavir effectiveness, respectively. All told, the simple biexponential model, when combined with the mechanistic understanding derived from the multiscale model, is able to accurately and efficiently infer the antiviral effectiveness of ABI-H2158 and entecavir separately during combination therapy. While not a direct comparison, fitting this biexponential model to the synthetic HBV RNA and HBV DNA data was 87 fold faster than fitting the full multiscale model Eq. (1) to the ABI-H2158 data (personal desktop, Intel(R) Core(TM) Ultra 7 265K (3.90 GHz) processor).

**Figure 5:**
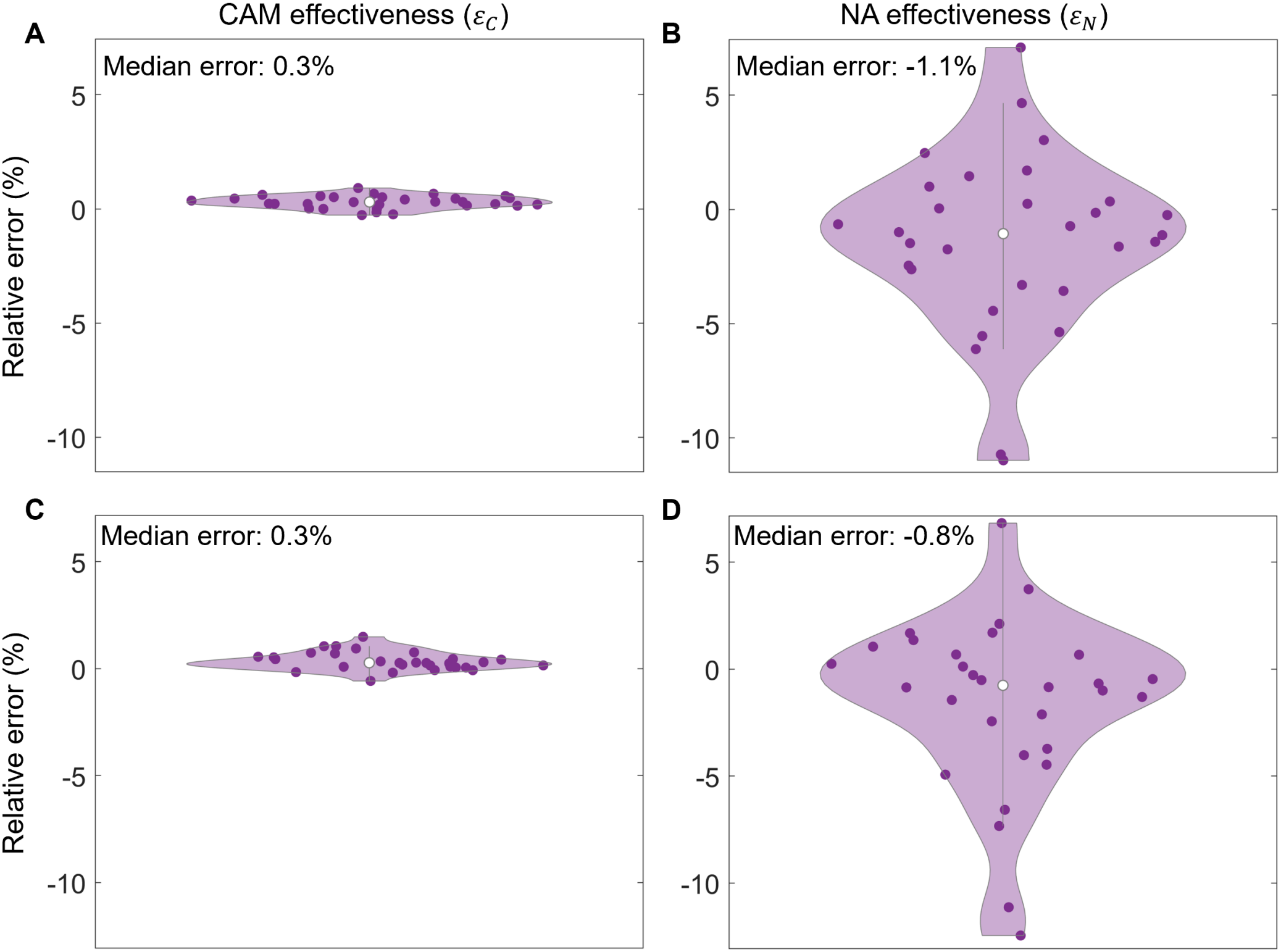
Relative error between the known ABI-H2158 and entecavir antiviral effectiveness against the estimated antiviral effects from the simple biexponential model. The percent relative error between the known individual antiviral effectivenesses *ε*_*C*_ and *ε*_*N*_ against the inferred estimates obtained by fitting the biexponential model in Eq. (20) to the HBV RNA and HBV DNA decay during CAM and NA combination therapy for 30 virtual participants. Panels on the left and right show the relative error in the estimate of the CAM and NA effectiveness, respectively. The top panels show the results from estimates based on sampling viral load at *t* = 0, 1, 6, 9, 13 and 20 days; in bottom panels, the viral load is sampled on days *t* = 0, 6, and 13 days.

Finally, this biphasic approach has fewer parameters to be estimated from limited clinical data than the multiscale model. We next tested if this simpler model can infer the antiviral effectiveness of combination therapy from less-frequently sampled viral load data. We considered the viral load data from the same 30 virtual participants sampled at three time points *t*_*i*_ = 0, 6, 13 days. We once again fit the biexponential model to the reduced synthetic data using Monolix and again calculated 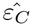 and 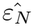 from these inferred parameters. Unsurprisingly, the second decay rate *λ*_2_ is less well-estimated using this limited data that does not capture the second phase of decline. Nevertheless, this simpler biphasic approach was once again able to infer the antiviral effectiveness. In Fig. 5C and D, we show the resulting percent relative errors between the estimated values of 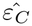 and 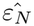, obtained by fitting the biexponential model in Eq. (20) to the limited data.

## Discussion

Many pgRNA-targetting antivirals, including CAMs, have recently entered clinical trials aimed at understanding their antiviral effectiveness [24]. Both HBV RNA and HBV DNA typically display biphasic declines during CAM monotherapy and we previously showed that these dynamics directly reflect the CAM effectiveness [9, 28]. Here, we extended this analysis to combination therapy of a NA with a pgRNA-targeting antiviral. We showed, both analytically and through simulated clinical trials, that the relative changes in HBV RNA and HBV DNA are sufficient to identify the antiviral effectiveness of each combination partner, separately. On first appreciation this is a remarkable finding, as we can differentiate the effectiveness of the two therapies by two readily available biomarkers (HBV DNA and HBV RNA). This is not the case for any other chronic viral infection with existing biomarkers, and may have important clinical applications in HBV therapy trials. Moreover, we illustrated how these dynamics can identify drug-drug interactions if the monotherapy effectivenesses of the combination partners are known.

This work extends our, and other’s, prior modeling of HBV dynamics during CAM monotherapy [9, 19, 28] to show how multiscale approaches clarify the intracellular mechanisms driving the dynamics of circulating HBV RNA and HBV DNA during combination therapy; pgRNA-targeting therapies act before HBV RNA is formed and NA-based therapies act after HBV RNA is formed, but before HBV DNA. We formalized this intuition via our analytical approximations to HBV RNA and HBV DNA dynamics during combination treatment. We verified these analytical approximation using simulated clinical trials of combination CAM and NA therapy using the full model. These virtual clinical trials showed that the median antiviral effect of both combination partners can be inferred from the relative decline in circulating biomarkers. We established the analogous result for combination treatments with asymmetric drug-drug interactions [2, 48].

These simulated clinical trials illustrated how the distinct mechanisms of action of NAs and pgRNA-targeting antivirals, in particular CAMs, result in decoupled HBV RNA and HBV DNA dynamics during combination therapy. While fitting multiscale models to longitudinal viral kinetic data allows for a mechanistic investigation of the intra- and extracellular mechanisms driving viral dynamics, this fitting is computationally expensive and requires frequent clinical measurements to inform the model parameters. Here, we also show that the relative HBV RNA and HBV DNA decline between baseline and the beginning of the final phase of decline directly reflect the antiviral effect of the pgRNA-targeting antiviral and the NA. We therefore leveraged this mechanistic understanding and fit a simple biexponential decay model to synthetic HBV RNA and HBV DNA data generated from simulated combination CAM and NA therapy. As this phenomenological model is quite simple, we were able to calculate explicit expressions linking the antiviral effectiveness of the combination partners with the estimated parameters of the phenomenological model. This phenomenological approach is able to accurately capture the effect of the pgRNA-targeting antiviral and the NA, with median relative errors of 0.3% and −1.1%, respectively, while being much more computationally efficient than the multiscale model. Further, we showed that this biphasic approach remains accurate when considering very limited circulating viral load data, with comparable accuracy using only viral load data at three time points.

Nevertheless, our modeling has some limitations. We did not include an antiviral immune response, which may be important, as a phase II trial of combination ABI-H2158 and entecavir was terminated early due to ALT flares [1, 4]. Further, pgRNA-targeting therapies, such as siRNA and ASOs, may have additional effects in stimulating both innate and adaptive immune responses, which are not considered here. We also did not explicitly model the pharmacokinetics of the drugs, but rather assumed that their antiviral effect was constant during daily dosing. Additionally, our modeling emphasizes the utility of measuring both HBV RNA and HBV DNA to quantify the effectiveness of pgRNA-targeting mono- and combination therapies. However, we did not model the dynamics of other circulating biomarkers like HBcrAg or HBsAg, which, as mentioned, may better reflect intracellular cccDNA activity and are the primary biomarkers for functional cure of chronic HBV [11].

All told, we established a predictive relationship between the relative log-decline in HBV RNA and HBV DNA and the antiviral effectiveness of each antiviral agent during combination pgRNA-targeting and NA treatment, even if these antivirals exhibit drug-drug interactions. We leveraged this mechanistic understanding to propose a clinically and computationally efficient approach to estimate antiviral effectiveness in the clinic and performed virtual clinical trials that showed our approximations are extremely accurate. Our results highlight the utility of mechanistic modeling in understanding viral dynamics during mono- and combination therapy and emphasize the distinct roles of HBV RNA and HBV DNA as important biomarkers of antiviral treatment effect in both monotherapy and combination therapy settings.

## Data Availability

The viral load data used in this modeling study is available as a CSV file and the Matlab code used in this work is available at https://github.com/ttcassid/HBV_CAM_Treatment/pgRNA targeting and NA combotherapy

https://github.com/ttcassid/HBV_CAM_Treatment/tree/main/pgRNA%20targeting%20and%20NA%20combotherapy

## Data availability

The Monolix script is available in Section *Monolix model used for data fitting* of the Supplemental Information of Iyaniwura et al. [28]. The viral load data used in this modeling study is available as a CSV file and the Matlab code used in this work is available at https://github.com/ttcassid/HBV_CAM_Treatment/pgRNA targeting and NA combotherapy.

## Acknowledgement

We thank Assembly Biosciences for supplying the data used in this analysis.

## Supplemental information

### Perturbation calculation of 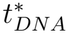

Here, we show that 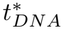 is well approximated by *t*_0_. Using the explicit expression for *V* (*t*) in Eq. (11), we calculate

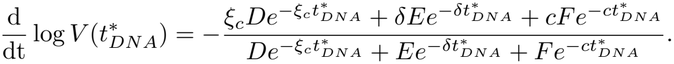

After the brief delay due to secretion of preformed rcDNA, the slope of HBV DNA decline on the logarithmic scale will continuously interpolate between the rates *c* and *δ*. At the transition between the final two phases of decline, we must have

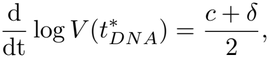

and so, after rearranging, we find

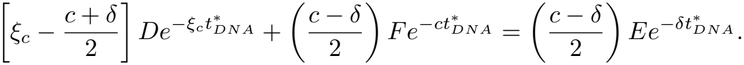

Now, as *ξ*_*c*_ *> c > δ*, the first term will decay the most rapidly as a function of *t*. We treat this term as a perturbation of the biphasic HBV DNA dynamics analyzed above and set *ϵ* = *D*, with *t*_0_ arising from the case where *ϵ* = 0. We write 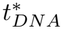 as a function of *ϵ* with

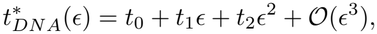

where *t*_0_ is given by Eq. (13). Now, using this expression for 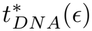, we find

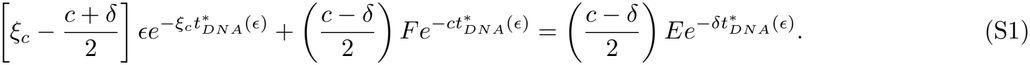

Now, we expand

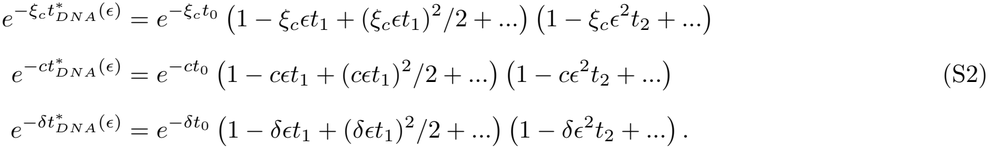

Inserting these expansions into Eq. (S1) and equating powers of *ϵ* gives

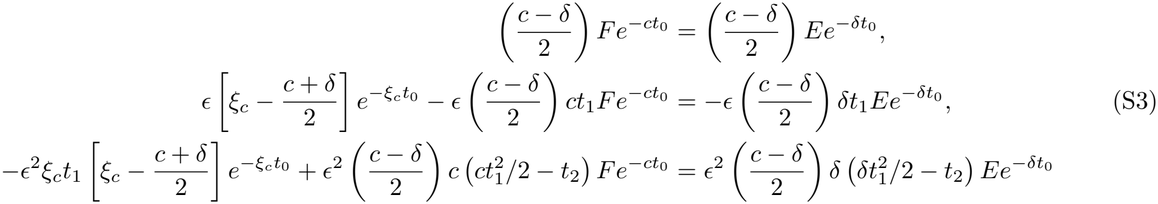

which, after using 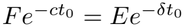 as these terms intersect at *t*_0_ in the zeroth order approximation, gives

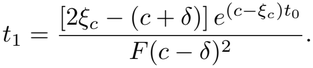

Then, using the expression for *t*_0_ at order *ϵ*^2^ gives

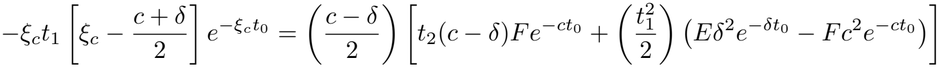

We use the expression for *t*_1_ to obtain

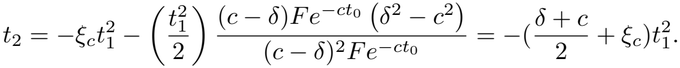

Using the population parameters in Table 1, the first order correction of 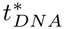 is given by *t*_1_*D* = −1.3 *×* 10^−7^, which is negligible in the calculation of 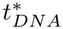. Further, we solved Eq. (S1) numerically to find 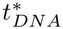 and compared this value against the approximations obtained via the perturbation analysis

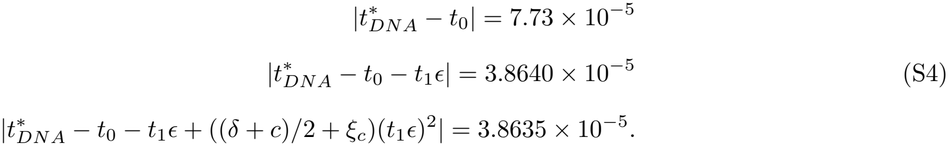

Consequently, the transition between the final two phases of decline of HBV DNA is well approximated by neglecting secretion of intracellular rcDNA that was formed prior to treatment initiation.

